# P300 amplitude and response to vagus nerve stimulation in difficult-to-treat depression: an event-related potential study

**DOI:** 10.64898/2026.12.18.26370894

**Authors:** Grüll Natalia, Gramser Anna, Treiber Michael, Tesar-Böhm Benjamin, Ludwig Michaela, Erhart Friedrich, Novak Klaus, Rössler Karl, Deng Zhi-De, Willinger Ulrike, Kraus Christoph, Deckert Matthias

**Author notes:** Corresponding author: Natalia Grüll MD, Department of Psychiatry and Psychotherapy, Medical University of Vienna, Spitalgasse 23, 1090 Vienna, Austria.

## Abstract

**Background:** Invasive vagus nerve stimulation (VNS) is a neuromodulatory treatment option for patients with difficult-to-treat depression (DTD). As no established predictors of treatment response exist, biomarkers that could optimize patient selection would be clinically valuable. A previous study found greater P300 amplitudes in responders to antidepressant VNS than in non-responders. This study aims to conceptually replicate this finding.

**Methods:** Of 18 patients with DTD treated with VNS for over one year, 15 (8 responders, 7 non-responders) were included in the primary analysis and performed an auditory oddball task. Mean amplitude and fractional-area latency of P300 were extracted from Fz, Pz and Cz electrodes. Group differences in P300 measures and behavioral data (accuracy, reaction time, missing reactions) were assessed with Mann-Whitney U tests. Spearman’s rank correlation tested the association between MADRS reduction and P300 measures, and a receiver operating characteristic (ROC) curve was calculated.

**Results:** Responders showed a higher mean P300 amplitude at Fz than non-responders (9.48 vs. 4.63 µV, *p* = .029), which correlated with MADRS reduction (ρ = .64, *p* = .010) and discriminated the groups (AUC = .84). No significant differences were found at Cz or Pz. Responders were more accurate than non-responders for rare and frequent tones, whereas reaction times did not differ.

**Conclusion:** The results suggest a greater P300 amplitude at Fz electrode in patients that respond to antidepressant VNS compared to non-responders, pointing to the frontal P300 as a candidate marker of VNS response.

## Introduction

Depressive disorders affect hundreds of millions of people worldwide and remain one of the leading causes of global disease burden (GBD 2019 Mental Disorders Collaborators, 2022). Around one third of patients with major depressive disorder do not achieve adequate remission in response to antidepressive treatment (Rush et al., 2022) and around 17% seem to develop chronic depression (Stegenga et al., 2012). Difficult-to-treat depression (DTD) is associated with substantial distress and functional impairment, as well as a considerable burden on health resources (Rush et al., 2022).

Multiple biological, psychological and social pathways - such as monoaminergic neurotransmission, glutamate/GABA, neurotrophins (BDNF), the stress/HPA axis, inflammation and genetic factors - are suggested to contribute to the pathophysiology of depression (Fries et al., 2023). Cognitive deficits such as decreased attention and emotion regulation in depressed patients have been linked to hypoconnectivity within the frontoparietal network and between the frontoparietal and dorsal attention networks (Kaiser et al., 2015). The attention system comprises an alerting, an orienting and an executive control network. Alerting relies on noradrenergic projections from the locus coeruleus to frontal and parietal cortices, orienting on dorsal and ventral frontoparietal areas, and executive control on cingulo-opercular and frontoparietal networks (Petersen and Posner, 2012). Patients with depression frequently show prefrontal hyperactivation during working memory tasks, believed to reflect compensatory strategies for reduced neural efficiency (Wang et al., 2015). Such hyperactivation decreases in patients who respond to vagus nerve stimulation (VNS) (Conway et al., 2013).

Invasive VNS is a neuromodulatory treatment for chronic and severe depression and is believed to modulate the locus coeruleus (LC)–noradrenergic system (Hulsey et al., 2017). After positive effects on mood and cognition were observed in patients with epilepsy, its use was extended to depression (Kamel et al., 2022). In a registry trial from the USA, 5-year response and remission rates with VNS (67.6% and 43.3%) significantly exceeded those with treatment as usual (Aaronson et al., 2017), and a systematic review reported response rates of 28–57% (Rosson et al., 2026). The recent one-year sham-controlled RECOVER trial narrowly missed its primary outcome - time in MADRS response - but active VNS significantly and durably improved several secondary outcomes, including CGI-I, masked ratings and quality of life (Conway et al., 2025).

About 80% of vagal fibers are sensory afferents, which primarily terminate in the nucleus tractus solitarius (NTS) in the medulla (Carreno and Frazer, 2017). From the NTS, projections lead to the medullary motor nuclei, the brainstem (LC, dorsal raphe nucleus [DRN], parabrachial nucleus, reticular formation) and the forebrain (amygdala, hypothalamus, bed nucleus of the stria terminalis, insular cortex), regions essential to the pathophysiology of depression (Carreno and Frazer, 2017). The antidepressant effect of VNS could be explained by long-term stimulation of norepinephrine and serotonin through the LC and DRN (Manta et al., 2009). In addition, there is evidence on the modulation of anti-inflammatory markers like CRP, IL-10, and interferon-γ (de Melo et al., 2025).

The effects of VNS on the LC - which projects to the frontal cortex - supposedly show neuro-electro-physiological correlates in terms of electroencephalographic event-related potentials (ERP-EEG). It is suggested that the attention-related P300 component indicates the activity of the noradrenergic enhancement of neural responsivity through the locus coeruleus-norepinephrine system (LC-NE) (Nieuwenhuis et al., 2005). Lesioning the LC in monkeys, for example, led to a decreased P300-like response (Pineda et al., 1989). Patients with depression have shown decreased P300 amplitudes and prolonged P300 latency, potentially reflecting the altered attentional and stimulus-evaluation processes associated with the disorder (Santopetro et al., 2025a).

The P300 displays an ERP-component that is typically assessed in oddball paradigms including task-relevant, rare stimuli (Polich, 2007). It is divided into the two subcomponents P3a and P3b. P3a is reflected by stimulus-driven frontal activity during task processing and P3b originates from temporal-parietal activity associated with attention and subsequent memory processing. The amplitude of P300 is suggested to reflect the attentional resources given to the task, whereas P300 latency indexes classification speed of stimuli (Polich, 2007).

In this regard, one previous study showed an increase in amplitude of P300 (in terms of a P3a component – see, e.g. Luck, 2014) in responders of antidepressant VNS (Neuhaus et al., 2007). In this investigation, differences in P300 amplitude and latency of 13 patients with depression were evaluated from baseline to 10 weeks after VNS treatment using an auditory oddball task. After separating the patients into 5 responders and 9 non-responders - defined by a 50% reduction of Hamilton Depression Rating Scale (HAMD) - a significant increase of peak P300 amplitude was found in responders of VNS at the Fz and Cz electrode (Neuhaus et al., 2007).

As VNS is invasive and predictors of response remain unclear, markers for patient stratification are crucial. This study aimed to extend the findings of Neuhaus et al. (2007) by comparing P300 amplitude and latency between VNS responders and non-responders using a standardized auditory oddball paradigm. In contrast to the previous study, we included patients after long-term VNS (≥1 year), since response develops gradually, with a median time to first response of 12 months (Aaronson et al., 2017). Furthermore, we examined whether P300 parameters could discriminate between responders and non-responders, and compared task performance (reaction time, accuracy, missing reactions) between groups.

## Methods

### Study sample

Patients with difficult-to-treat depression (DTD) who had received antidepressant VNS at the Department of Psychiatry and Psychotherapy, Medical University of Vienna, for over one year were included between January 2024 and August 2026. All 18 patients were also taking part in the ongoing RESTORE-LIFE study (ClinicalTrials.gov: NCT03320304). Inclusion criteria were age ≥18 years, ability to provide written informed consent, a chronic (>2 years) or recurrent (≥2 preceding episodes) major depressive episode that had not responded to an adequate number of treatments, including at least one conventional antidepressant treatment (i.e. antidepressant drug, electroconvulsive therapy, formal psychotherapy), VNS treatment for over one year, compliance with frequent outpatient visits and willingness to complete all evaluations. Patients with a current or past psychotic disorder, a neurological disorder contraindicating VNS, current substance abuse or dependence, or a current severe personality disorder were excluded. Baseline MADRS scores and sociodemographic and clinical parameters were retrospectively taken from each patient’s baseline screening. The table of concomitant medication is attached in the Supplementary Materials (Table S1). The study was approved by the Ethics Committee of the Medical University of Vienna (1538/2022) and conducted in accordance with the Declaration of Helsinki.

### VNS treatment and stimulation parameters

The clinical decision for VNS treatment was done prior to study participation. Within six weeks to one week before VNS implantation, a baseline MADRS assessment was conducted, which was assessed retrospectively for this study. The default stimulation settings of VNS after implantation were set to 0.25 mA output current, 20 Hz frequency and 150 µsec pulse width. ON/OFF time was set to 30 sec ON, 5min OFF. The output current was individually adapted during titration visits, considering the patient’s tolerance and only increased in steps of 0.25 mA, to an upper limit of 2.5 mA. Frequency, pulse width and ON/OFF time could be adjusted by clinician’s choice. Other antidepressant treatments including pharmacotherapy, electroconvulsive therapy, transcranial magnet stimulation and psychotherapy were continued upon clinical evaluation.

Treatment response was defined as a reduction of MADRS score from baseline to the day of the EEG measurement of at least 50% from baseline. From the initial 18 participants, 8 patients were categorized as responders and 10 patients as non-responders. After exclusion of two patients because of insufficient EEG data quality and one patient due to a missing dataset, the final analysis comprised 15 patients (8 responders and 7 non-responders).

### EEG measurements and ERP assessment

Patients with antidepressant VNS for over one year underwent one EEG measurement between 2024 and 2026 at the ERP laboratory of the Department of Neurology, Medical University of Vienna. Patients sat in a padded chair inside an electrically shielded, sound-attenuated chamber. A BrainCap Fast’n Easy 64-channel cap (54, 56 or 58 cm, depending on head circumference) with Ag/AgCl electrodes filled with abrasive gel (Abralyt 2000) was used. Two electrodes, lateral to the left eye and below the right eye, captured eye artifacts. One additional electrode was placed approximately 2 cm below the left earlobe to capture potential signal from the VNS electrode. Data were recorded with BrainVision Recorder (Version 1.23) and a BrainAmp Standard DC amplifier (Brain Products GmbH), with FCz as reference and AFz as ground, an online bandpass filter of 0.016–200 Hz and a sampling rate of 1000 Hz. VNS was turned off 20 minutes before and during the measurement. On the day of the measurement, another MADRS was administered.

Preprocessing and P300 extraction were done using EEGLAB (version 2024.2.1) and ERPLAB within MATLAB. Data were band-pass filtered (0.1–30 Hz) and resampled to 256 Hz to reduce computation time. Bad channels were detected using clean_rawdata and interpolated. Data were re-referenced to the average of TP9 and TP10, approximating an averaged mastoid reference. Independent component analysis (extended infomax, runica) was run, and components classified by ICLabel as eye artifacts with >90% probability were removed. Epochs were extracted from −200 to 800 ms relative to stimulus onset and baseline-corrected (−200 to 0 ms). Epochs were rejected if the peak-to-peak amplitude within a 200 ms moving window (100 ms step) exceeded 100 µV at Fz, Cz or Pz. A minimum of 30 artifact-free correct epochs per condition was required, following the approach of Neuhaus et al. P300 mean amplitude and 50% fractional-area latency were calculated at Fz, Cz and Pz within a collapsed localizer window (Luck, 2014) derived from the grand-average rare-minus-frequent difference wave across all patients and electrodes (289–410 ms).

### Auditory oddball task (behavioral data acquisition)

ERP measurements were captured during an auditory oddball paradigm programmed in E-Prime 2.0 based on Luck (2014), consisting of two sound-familiarization tests, two practice blocks and four main blocks. During familiarization, patients got used to the headphones (silicone earpieces for passive noise cancellation), the tones (presented for 5000 ms and 130 ms) and a ringing bell sound. Volume was adapted individually if necessary. Stimuli were sine-wave tones, either high (1000 Hz) or low pitched (500 Hz), with 15 ms rise and fall times and a 100 ms plateau (total duration 130 ms). The interstimulus interval varied randomly between 1400 and 1600 ms in 16 ms steps (1530–1730 ms per item).

Patients rested their right index finger on the key “n” and their right ring finger on “m”. With eyes closed, they pressed with their index finger in response to the high tone and with their ring finger in response to the low tone. A ringing bell signaled the end of the task. Each practice block started with 4 frequent tones, followed by 3 rare and 8 frequent tones in randomized order. The rare tone was 1000 Hz in the first and 500 Hz in the second practice block. Each main block comprised 100 trials: four initial frequent tones, followed by 11 rare and 85 frequent tones (blocks 1–2) or 10 rare and 86 frequent tones (blocks 3–4) in randomized order, totaling 358 frequent (89.5%) and 42 rare (10.5%) trials. Rare and frequent tone assignments were reversed between A and B blocks, presented in an ABBA sequence for counterbalancing.

Reaction time and accuracy (proportion of correct trials) were recorded, and event markers coded correct and incorrect responses in the EEG. Incorrect responses were classified as commission errors (wrong key) or omission errors (no response). Behavioral data were available from 17 patients (8 responders, 9 non-responders).

### Statistical analysis

MATLAB (version R2025b; TheMathWorks, Inc.) and RStudio (version 2026.09.0+174, Posit Software) were used for all statistical analyses. Patients were split into responders and non-responders based on their individual MADRS change from baseline to the day of the EEG measurement. In line with consensus recommendations, a change in MADRS score of 50 percent or more was considered as response (Rush et al., 2006). Differences in sociodemographic and clinical characteristics between the two groups were tested using two-sided Mann-Whitney U tests for continuous variables and Fisher’s exact test for sex. Differences between responders and non-responders regarding P300 amplitude and latency were assessed by Mann-Whitney U test. Spearman rank order correlation was used to analyse associations between clinical response and P300 amplitude at Fz. A Receiver Operating Characteristic (ROC) was calculated to evaluate the ability of P300 amplitude at Fz to discriminate responders from non-responders. Regarding behavioral data, Shapiro Wilk tests were used to test for normality of data. Mann-Whitney U tests were subsequently used to compare accuracy, reaction time, commission and omission error of responders and non-responders. Given the small sample size and the preliminary nature of this conceptual replication, no correction for multiple comparisons was applied.

## Results

### Sociodemographic and clinical characteristics

In total, 18 patients with DTD who received VNS for over one year were included in this study. Three datasets had to be excluded for ERP analysis because the recordings were dominated by artifacts and did not yield the minimum number of 30 artifact-free epochs required for ERP averaging. The remaining 15 patients were categorized into 8 responders and 7 non-responders, based on a MADRS reduction of ≥ 50%. Mean age was 53.3 ± 10.5 years and 80% (12 out of 15) of included patients were female. Sociodemographic and clinical data are displayed in table 1. Responders did not differ significantly regarding age, baseline MADRS score, duration of disease, number of failed treatments or sex distribution

**Table 1.**
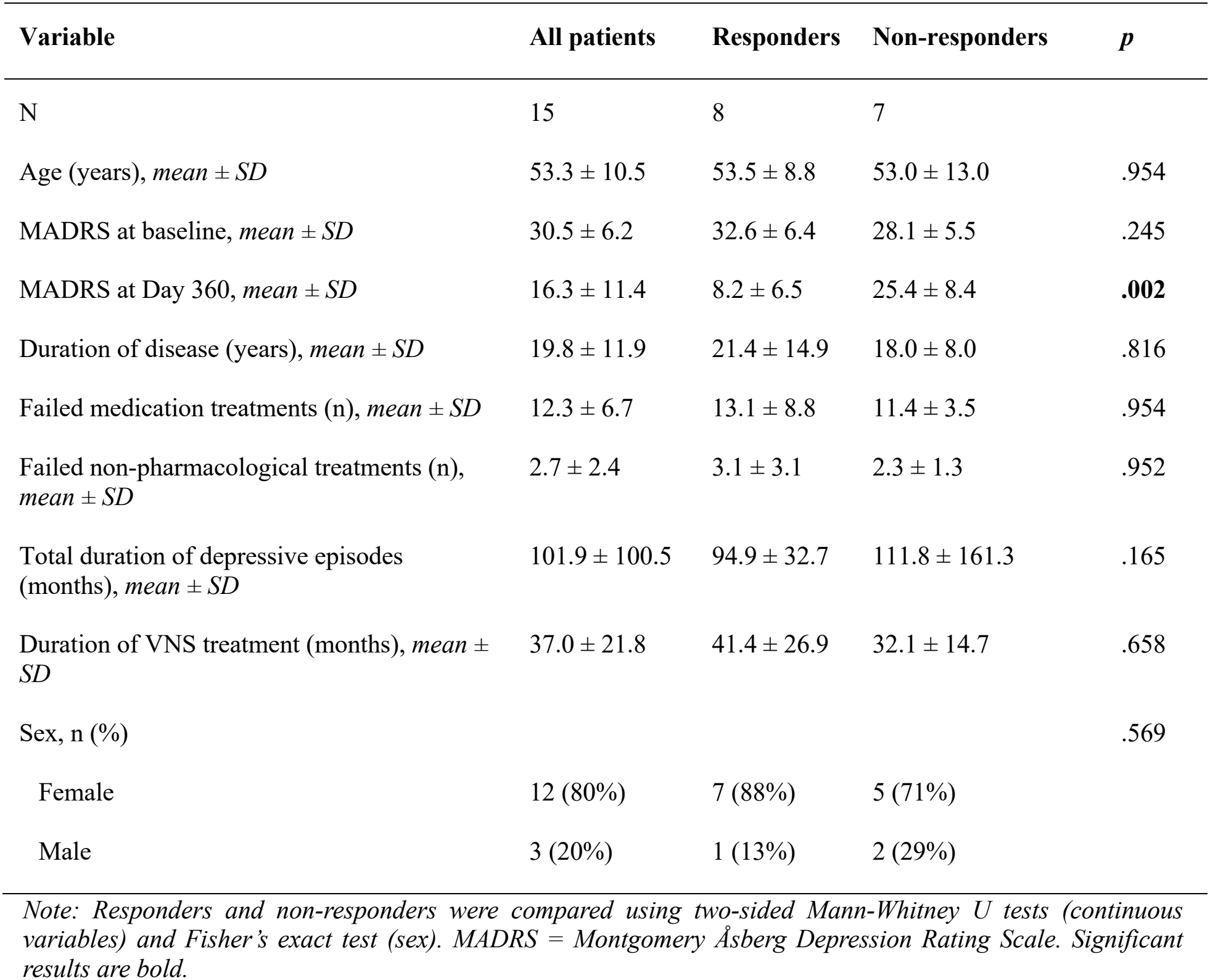
Sociodemographic and clinical characteristics.

| **Variable** | **All patients** | **Responders** | **Non-responders** | ***p*** |
|---|---|---|---|---|
| N | 15 | 8 | 7 |  |
| Age (years), *mean ± SD* | 53.3 ± 10.5 | 53.5 ± 8.8 | 53.0 ± 13.0 | .954 |
| MADRS at baseline, *mean ± SD* | 30.5 ± 6.2 | 32.6 ± 6.4 | 28.1 ± 5.5 | .245 |
| MADRS at Day 360, *mean ± SD* | 16.3 ± 11.4 | 8.2 ± 6.5 | 25.4 ± 8.4 | **.002** |
| Duration of disease (years), *mean ± SD* | 19.8 ± 11.9 | 21.4 ± 14.9 | 18.0 ± 8.0 | .816 |
| Failed medication treatments (n), *mean ± SD* | 12.3 ± 6.7 | 13.1 ± 8.8 | 11.4 ± 3.5 | .954 |
| Failed non-pharmacological treatments (n), *mean ± SD* | 2.7 ± 2.4 | 3.1 ± 3.1 | 2.3 ± 1.3 | .952 |
| Total duration of depressive episodes (months), *mean ± SD* | 101.9 ± 100.5 | 94.9 ± 32.7 | 111.8 ± 161.3 | .165 |
| Duration of VNS treatment (months), *mean ± SD* | 37.0 ± 21.8 | 41.4 ± 26.9 | 32.1 ± 14.7 | .658 |
| Sex, n (%) |  |  |  | .569 |
| Female | 12 (80%) | 7 (88%) | 5 (71%) |  |
| Male | 3 (20%) | 1 (13%) | 2 (29%) |  |

*Note: Responders and non-responders were compared using two-sided Mann-Whitney U tests (continuous variables) and Fisher’s exact test (sex). MADRS = Montgomery Åsberg Depression Rating Scale. Significant results are bold.*

### P300 amplitude and latency in responders and non-responders of antidepressant VNS

Results of P300 amplitude and latency for rare stimuli are displayed in Table 2. In VNS responders, mean P300 amplitude at Fz (µV) was significantly greater (*M* = 9.48, *SD* = 5.26; *Mdn* = 9.95, *IQR* = [7.34, 12.62]) than in non-responders (*M* = 4.63, *SD* = 1.76; *Mdn* = 5.03, *IQR* = [4.37, 5.57]) (*U* = 47, *p* = .029, *r*_rb_ = .68). Clinical response measured by MADRS reduction correlated with P300 amplitude at Fz (ρ = .64, *p* = .010; Figure 2). At Cz (*U* = 39, *p* = .232, *r*_rb_ = .39) and Pz (*U* = 36, *p* = .397, *r*_rb_ = .29), P300 amplitudes did not differ between groups and did not correlate with MADRS reduction (Cz: ρ = .21, *p* = .462; Pz: ρ = .17, *p* = .545). Regarding P300 latency (ms), there were no significant differences between groups at all electrode sites (Fz: U = 17, *p* = .383, *r*_rb_ = –.31; Cz: U = 18, *p* = .731, *r*_rb_ = –.14; Pz: U = 10, *p* = .073, *r*_rb_ = –.59) and no significant correlations with MADRS reduction (Fz: ρ = –.01, *p* = .982; Cz: ρ = .04, *p* = .893; Pz: ρ = –.28, *p* = .329). In the ROC analysis (see figure 3), P300 mean amplitude at Fz discriminated responders from non-responders with an AUC of .84, 95% CI [.59, 1.00], a sensitivity of .75, a specificity of 1.00 (exact permutation test, *p* = .029). The optimal cut-off (Youden index) was 7.13 µV. Results of P300 amplitude and latency for frequent stimuli and for the rare – frequent difference are displayed in the supplementary material (Supplementary Tables S1 and S2). The grand average ERPs of the rare stimuli in responders and non-responders by channel are visualized in Figure 1. The corresponding figures of the frequent stimuli and for the rare – frequent difference are available in the supplementary material (Figures S1 and S2).

**Figure 1.**
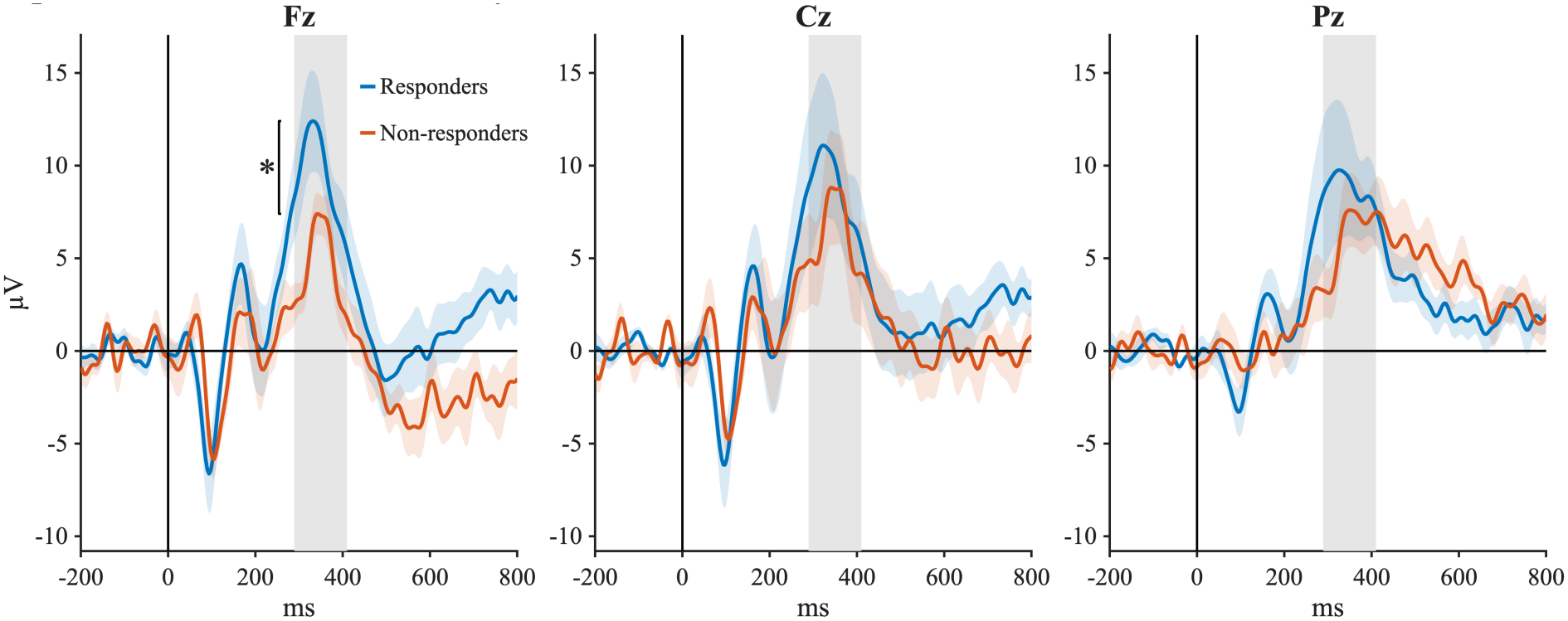
Grand average ERP components (frequent stimuli) of responders and non-responders by channel, collapsed localizer window of 289-410 ms post-stimulus (n=15). Shaded brands represent the standard error of the mean.

**Figure 2.**
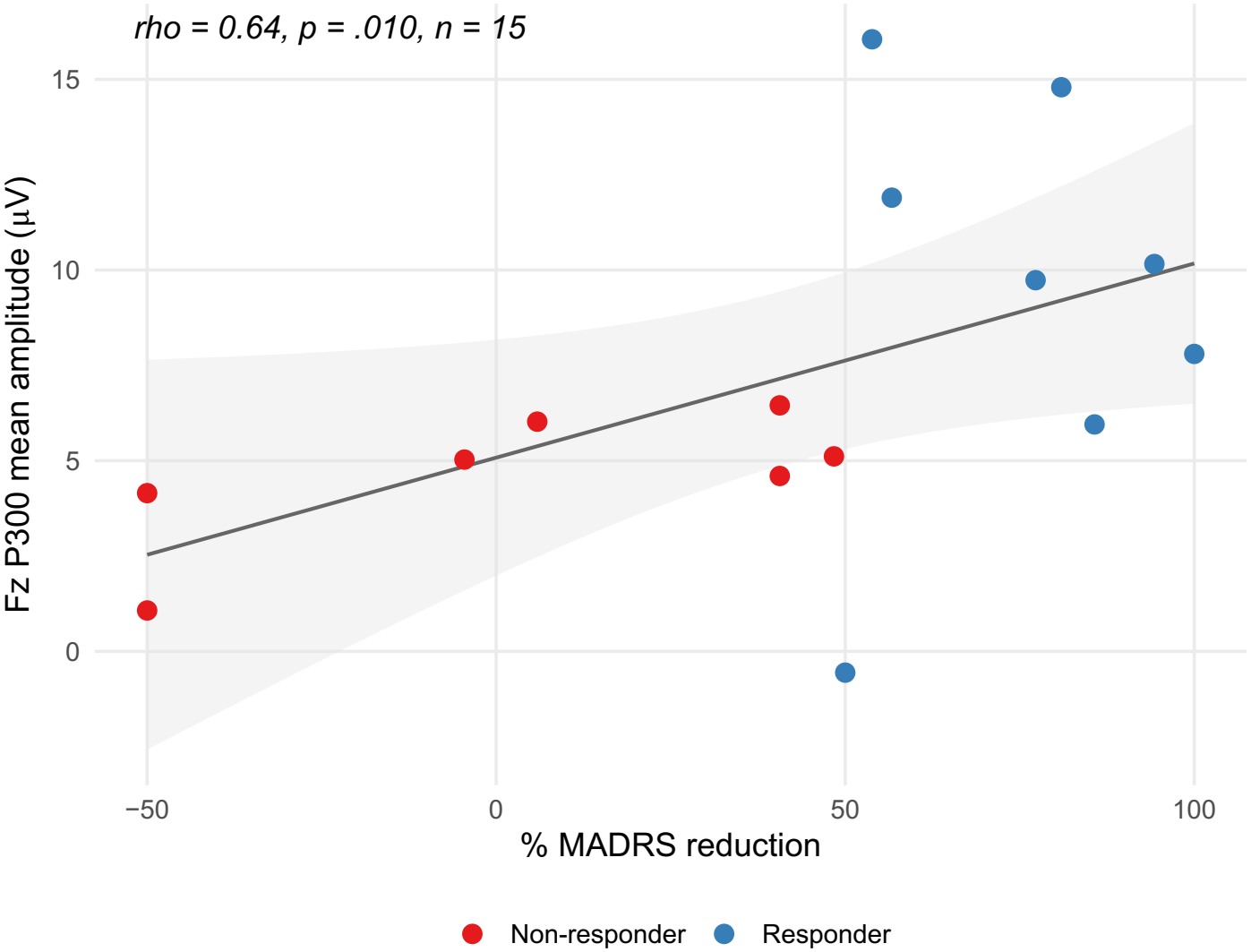
Spearman Rank Correlation of P300 amplitude at Fz with clinical response (MADRS reduction from baseline to after long-term VNS).

**Figure 3.**
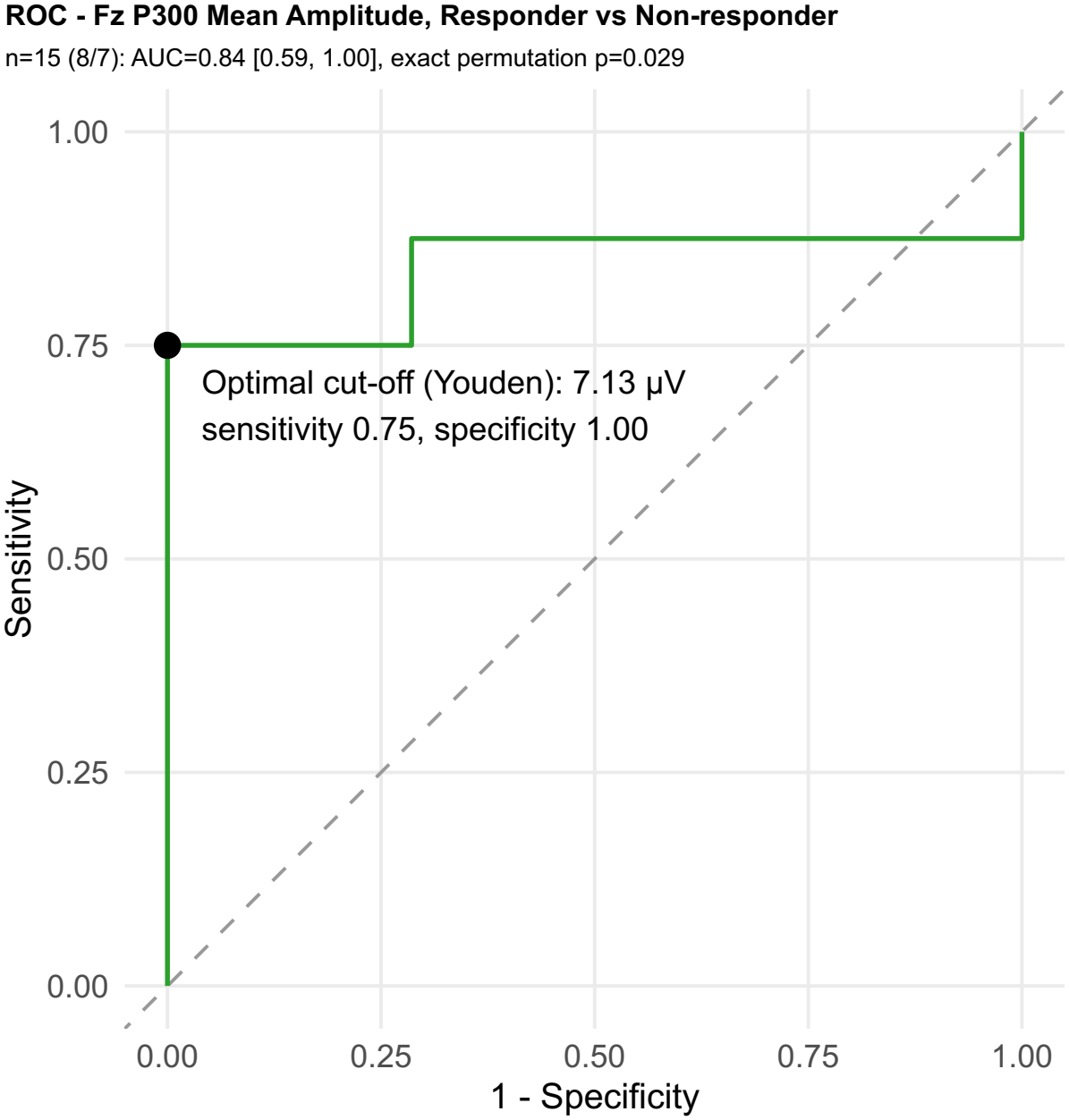
Receiver Operation Characteristic (ROC) Curve for P300 amplitude at Fz.

**Table 2.** P300 amplitude and latency (rare stimuli) in responders and non-responders.

| Channel | Parameter | Responders (*mean ± SD)* | Non-Responders *(mean ± SD)* | MWU p | Spearman’s ρ | Spearman’s p |
|---|---|---|---|---|---|---|
| Fz | P300 amplitude [μV] | 9.48 ± 5.26 | 4.63 ± 1.76 | **.029** | .64 | **.010** |
| Fz | P300 latency [ms] | 344.0 ± 12.8 | 347.1 ± 18.8 | .383 | -.01 | .982 |
| Cz | P300 amplitude [μV] | 8.92 ± 8.51 | 6.37 ± 6.75 | .232 | .21 | .462 |
| Cz | P300 latency [ms] | 343.6 ± 14.1 | 347.9 ± 18.8 | .731 | .04 | .893 |
| Pz | P300 amplitude [μV] | 8.84 ± 8.38 | 6.10 ± 4.29 | .397 | .17 | .545 |
| Pz | P300 latency [ms] | 351.6 ± 14.2 | 363.5 ± 14.2 | .073 | -.28 | .329 |

*Note: MWU = Mann-Whitney U-test; Fz = frontal midline electrode; Cz = central midline electrode; Pz = parietal midline electrode. Significant results are bold.*

### Behavioral Data

Behavioral data are displayed in Table 3. As not all variables were normally distributed (Shapiro–Wilk, *p*s < .05), Mann–Whitney *U* tests were used. Responders showed higher accuracy than non-responders for rare (*Mdn* = 97.6% vs. 61.9%; *U* = 13.0, *p* = .027, *r*_rb_ = .54) and frequent stimuli (*Mdn* = 99.3% vs. 84.9%; *U* = 14.0, *p* = .036, *r*_rb_ = .51). Non-responders had higher commission error rates for rare stimuli (*Mdn* = 38.1% vs. 2.4%; *U* = 12.5, *p* = .021, *r*_rb_ = .55) and higher omission error rates for frequent stimuli (*Mdn* = 9.2% vs. 0.4%; *U* = 13.5, *p* = .027, *r*_rb_ = .53). Omission errors for rare stimuli (*p* = .321), commission errors for frequent stimuli (*p* = .074) and reaction times (rare: *p* = .606; frequent: *p* = 1.000) did not differ significantly.

**Table 3.** Behavioral data of responders and non-responders.

| Measure | Responders (*n* = 8) | Non-responders (*n* = 9) | *U* | *p* | *r*<sub>rb</sub> |
|---|---|---|---|---|---|
| **Correct responses (%), *Mdn* (range)** |  |  |  |  |  |
| Rare | 97.6 (57.1–100.0) | 61.9 (11.9–100.0) | 13.0 | **.027** | .54 |
| Frequent | 99.3 (57.5–100.0) | 84.9 (2.0–99.4) | 14.0 | **.036** | .51 |
| **Omission errors (%), *Mdn* (range)** |  |  |  |  |  |
| Rare | 0.0 (0.0–2.4) | 0.0 (0.0–23.8) | 25.0 | .321 | .30 |
| Frequent | 0.4 (0.0–19.0) | 9.2 (0.3–78.5) | 13.5 | **.027** | .53 |
| **Commission errors (%), *Mdn* (range)** |  |  |  |  |  |
| Rare | 2.4 (0.0–40.5) | 38.1 (0.0–81.0) | 12.5 | **.021** | .55 |
| Frequent | 0.3 (0.0–23.5) | 5.9 (0.3–82.7) | 17.0 | .074 | .45 |
| **Reaction time (ms), *M ± SD*** |  |  |  |  |  |
| Rare | 477.0 ± 71.0 | 514.6 ± 139.6 | 30.0 | .606 | .14 |
| Frequent | 419.6 ± 95.4 | 419.0 ± 117.8 | 36.0 | 1.000 | .00 |

*Note.* Values are presented as medians (range). Group differences were tested with Mann–Whitney *U* tests (exact two-sided *p*). Accuracy and error rates are percentages of all rare and frequent stimuli, respectively. Significant results are bold.

## Discussion

This study extends earlier work on the P300 as a marker of VNS response (Neuhaus et al., 2007) by examining patients after at least one year of stimulation, when the clinical effect of VNS is expected to have fully developed.

This study conceptually followed the approach of Neuhaus et al. (2007), with several methodological differences. First, since the median time to response to VNS in DTD is 12 months (Aaronson et al., 2017), we included patients after more than one year of treatment, in contrast to the 10-week timepoint of the previous study. Second, our oddball paradigm was based on Luck (2014) and differed in stimulus classes and target probability. Third, we analyzed mean amplitude and fractional area latency rather than peak amplitude and latency. Mean amplitude is not biased by noise level or trial number and is less affected by latency variability, and fractional area latency provides a more reliable estimate of group differences (Luck, 2014). These modifications follow current methodological recommendations to improve reproducibility and comparability.

The results of our study were mostly consistent with the previous findings, as P300 amplitude at the Fz electrode was significantly higher in responders to antidepressant VNS compared to non-responders. Furthermore, we did not find significant differences in P300 amplitude at Pz as well as in P300 latency across all three electrodes. However, in contrast to the previous study, there was no significant difference in Cz electrode, although the amplitude was numerically higher and displayed a visual tendency of increase in responders compared to non-responders. Clinical improvement measured by MADRS reduction from baseline to long-term VNS treatment (over one year) correlated with mean P300 amplitude at Fz, mirroring previous results from Neuhaus and colleagues. Fz amplitude differentiated between responders and non-responders in the ROC. This suggests that P300 amplitude at the Fz electrode may capture a neurophysiological process involved in antidepressant VNS response after over one year of treatment. Nevertheless, given the small sample, the wide confidence interval and the absence of an independent validation sample, these findings should be regarded as preliminary.

The results of behavioral data imply that responders had a higher accuracy than non-responders for rare and frequent stimuli. Non-responders made more incorrect responses to rare stimuli and more omission errors to frequent stimuli, whereas reaction times did not differ between groups. Those results are consistent with a response to VNS treatment, as responders show better attentional performance than non-responders. Difficulties with the response mapping in these patients cannot be ruled out and may have contributed to the observed group differences in both behavioral data and P300 amplitude.

Depression has been associated with dysfunction within large-scale attention networks, including reduced connectivity within the frontoparietal control network and between frontoparietal and dorsal attention networks (Kaiser et al., 2015) as well as reduced P300 amplitudes to target stimuli (Arıkan et al., 2024; Key et al., 2022). As P300 amplitude is thought to reflect the attentional resources allocated to a task (Polich, 2007) the larger P300 amplitudes and higher accuracy observed in responders may indicate a more efficient allocation of attention to task-relevant stimuli. Moreover, the alerting network, which maintains vigilance during task performance, relies on noradrenergic projections from the locus coeruleus (LC) to frontal and parietal cortices (Petersen and Posner, 2012), and the P300 has been linked to phasic LC–noradrenergic activity (Nieuwenhuis et al., 2005). As VNS modulates LC activity via vagal afferents to the nucleus tractus solitarius (Hulsey et al., 2017) the higher P300 amplitudes in responders might reflect a more effective engagement of the LC–noradrenergic system by VNS.

P300 amplitude has been suggested as a candidate marker for depression (Arıkan et al., 2024). Since VNS is thought to act through noradrenergic pathways (Manta et al., 2009), the association between P300 amplitude and clinical response observed here may point to noradrenergic involvement. A frontal contribution is plausible, as the LC projects to the frontal cortex and the association was observed only at Fz. Effects of other antidepressant treatments on P300 amplitude are inconsistent. Antidepressant medication showed no effect (Zhou et al., 2018) and a systematic review on ECT included two studies reporting associations between P300 measures and remission in opposite directions (Simon et al., 2021). Findings on P300 latency are similarly mixed. One recent study found no difference from healthy controls (Arıkan et al., 2024) while other work suggests depression-related latency impairment (Santopetro et al., 2025b). We found no effect on P300 latency, possibly because latency is a less sensitive marker in depression than amplitude. Taken together, P300 amplitude appears to be the more consistent marker and may be better suited to capture clinically relevant changes in attentional processing during treatment.

The P300 component may therefore represent a promising predictor of response to antidepressant VNS. Given the invasiveness of the procedure and the delayed onset of clinical response, with a median time to first response of 12 months (Aaronson et al., 2017) markers that allow early identification of likely responders would be of considerable clinical value. Compared with other neuroimaging methods, ERP assessment is non-invasive, inexpensive and widely available, and the close link to neurotransmission makes them potentially valuable as treatment biomarkers (Luck, 2014).

### Limitations

The small sample size of 16 patients (after exclusion of recordings of three non-responders) in the primary analysis and no multiple correction limit the generalizability of the findings. Women were overrepresented, and given the small sample size, sex could not be adjusted for in a multivariable analysis. As there were no baseline EEG data available, individual changes of P300 measures from baseline to long-term VNS could not be assessed. It can therefore not be determined whether the increase in amplitude reflects a treatment effect or a trait difference present before treatment. This limitation will be addressed in an ongoing longitudinal study, in which baseline EEG data will be included in the analysis. Lastly, concomitant medication can affect P300. Patients with DTD have advanced stages of depression with substantial impairments in every domain of their lives. Mechanistic studies on antidepressant response in advanced stages of the disease are scarce and hard to conduct. Nevertheless, our study offers promising new data regarding the prediction of VNS treatment response.

## Conclusions

Consistent with the P300 amplitude increases reported in VNS responders (Neuhaus et al., 2007), our results suggest a higher frontal P300 amplitude in patients responding to antidepressant VNS compared to non-responders, whereas P300 latency did not differ between groups. Clinical improvement after long-term VNS treatment correlated with mean P300 amplitude at the Fz electrode, which also discriminated responders from non-responders. As P300 is believed to be associated with the LC system, these findings may reflect a neurophysiological correlate of VNS response and suggest that frontal P300 amplitude may be a candidate marker of treatment response, warranting prospective studies with baseline assessments and larger, independent samples. Responders also performed better on the task, with higher accuracy and fewer errors than non-responders, while reaction times were similar.

## Data Availability

All data produced in the present study are available upon reasonable request to the authors.

## Data availability

Data are available from the corresponding author upon reasonable request.

## Declaration of generative AI and AI-assisted technologies in the manuscript preparation process

During the preparation of this work, the authors used Claude Sonnet 5.5 (Anthropic) for minor language editing, as in rephrasing and grammar polishing of individual sentences in order to improve readability and language of the manuscript. After using this tool, the authors reviewed and edited the content as needed and take full responsibility for the content of the published article.

