## Supplementary Material for "P300 amplitude and response to vagus nerve stimulation in difficult-to-treat depression: an event-related potential study"

### Supplementary Tables



| | |
|---|---|
| **Table S1.** Concomitant medication | 2 |
| **Table S2.** P300 amplitude and latency (frequent stimuli) | 3 |
| **Table S3.** P300 amplitude and latency (rare – frequent difference) | 3 |



### Supplementary Figures



| | |
|---|---|
| **Figure S1.** Grand average ERPs (frequent stimuli) | 4 |
| **Figure S2.** Grand average ERPs (rare – frequent difference) | 4 |

### Table S1

*Concomitant psychiatric medication in responders and non-responders.*

| Medication | Responders (n = 8) | Non-responders (n = 10) | *p* |
|---|---|---|---|
| **SSRI** | **3 (37.5)** | **3 (30.0)** | **1.000** |
| Escitalopram | 1 (12.5) | 2 (20.0) | |
| Paroxetine | 1 (12.5) | 1 (10.0) | |
| Sertraline | 1 (12.5) | 0 (0.0) | |
| **SNRI** | **3 (37.5)** | **2 (20.0)** | **.608** |
| Duloxetine | 0 (0.0) | 1 (10.0) | |
| Milnacipran | 2 (25.0) | 0 (0.0) | |
| Venlafaxine | 1 (12.5) | 1 (10.0) | |
| **Tri-/tetracyclic antidepressants** | **0 (0.0)** | **3 (30.0)** | **.216** |
| Amitriptyline | 0 (0.0) | 1 (10.0) | |
| Clomipramine | 0 (0.0) | 1 (10.0) | |
| Maprotiline | 0 (0.0) | 1 (10.0) | |
| Melitracen | 0 (0.0) | 1 (10.0) | |
| Opipramol | 0 (0.0) | 1 (10.0) | |
| **MAO inhibitors** | | | |
| Tranylcypromine | 1 (12.5) | 1 (10.0) | 1.000 |
| **Other antidepressants** | **4 (50.0)** | **7 (70.0)** | **.630** |
| Bupropion | 2 (25.0) | 1 (10.0) | |
| Mirtazapine | 0 (0.0) | 3 (30.0) | |
| Trazodone | 3 (37.5) | 4 (40.0) | |
| Vortioxetine | 0 (0.0) | 1 (10.0) | |
| **Antipsychotics** | **4 (50.0)** | **5 (50.0)** | **1.000** |
| Aripiprazole | 1 (12.5) | 1 (10.0) | |
| Flupentixol | 0 (0.0) | 1 (10.0) | |
| Levomepromazine | 0 (0.0) | 1 (10.0) | |
| Olanzapine | 0 (0.0) | 1 (10.0) | |
| Prothipendyl | 1 (12.5) | 2 (20.0) | |
| Quetiapine | 1 (12.5) | 2 (20.0) | |
| Risperidone | 1 (12.5) | 0 (0.0) | |
| **Mood stabilizers** | | | |
| Lithium | 3 (37.5) | 0 (0.0) | .069 |
| **Gabapentinoids** | | | |
| Pregabalin | 3 (37.5) | 3 (30.0) | 1.000 |
| **Benzodiazepines / Z-drugs** | **0 (0.0)** | **3 (30.0)** | **.216** |
| Clonazepam | 0 (0.0) | 1 (10.0) | |
| Zolpidem | 0 (0.0) | 2 (20.0) | |
| **Psychostimulants** | **1 (12.5)** | **4 (40.0)** | **.314** |
| Lisdexamfetamine | 1 (12.5) | 1 (10.0) | |
| Methylphenidate | 0 (0.0) | 3 (30.0) | |

Values are n (%) of patients; Group comparisons were performed at class level with Fisher's exact test. MAO = monoamine oxidase; SNRI = serotonin–norepinephrine reuptake inhibitor; SSRI = selective serotonin reuptake inhibitor

**Table S2**

*P300 amplitude and latency (frequent stimuli) in responders and non-responders.*

| Channel | Parameter | Responders (mean ± SD) | Non-responders (mean ± SD) | MWU $p$ | Spearman’s $\rho$ | Spearman’s $p$ |
|---|---|---|---|---|---|---|
| Fz | P300 amplitude [µV] | 4.12 ± 3.78 | 1.16 ± 1.44 | .072 | .50 | .056 |
| Fz | P300 latency [ms] | 356.1 ± 22.3 | 345.4 ± 27.7 | .694 | .04 | .889 |
| Cz | P300 amplitude [µV] | 3.50 ± 3.28 | 1.57 ± 1.97 | .397 | .09 | .761 |
| Cz | P300 latency [ms] | 353.4 ± 23.4 | 341.2 ± 21.9 | .491 | .04 | .881 |
| Pz | P300 amplitude [µV] | 1.97 ± 2.24 | 0.41 ± 1.30 | .232 | .23 | .408 |
| Pz | P300 latency [ms] | 348.5 ± 25.5 | 349.3 ± 26.3 | .414 | −.36 | .201 |

*Note.* MWU = Mann-Whitney U test; Fz = frontal midline electrode; Cz = central midline electrode; Pz = parietal midline electrode. Responders n = 8; non-responders n = 7 (n = 6 for Cz and Pz latency). No result was significant.

**Table S3**

*P300 amplitude and latency (rare − frequent difference) in responders and non-responders.*

| Channel | Parameter | Responders (mean ± SD) | Non-responders (mean ± SD) | MWU $p$ | Spearman’s $\rho$ | Spearman’s $p$ |
|---|---|---|---|---|---|---|
| Fz | P300 amplitude [µV] | 5.36 ± 3.70 | 3.47 ± 2.41 | .336 | .40 | .135 |
| Fz | P300 latency [ms] | 337.1 ± 16.1 | 344.5 ± 23.2 | .281 | −.07 | .805 |
| Cz | P300 amplitude [µV] | 5.42 ± 5.82 | 4.80 ± 6.15 | .463 | .16 | .558 |
| Cz | P300 latency [ms] | 340.7 ± 16.9 | 348.2 ± 21.0 | .535 | −.01 | .964 |
| Pz | P300 amplitude [µV] | 6.87 ± 6.54 | 5.69 ± 4.24 | .867 | .09 | .761 |
| Pz | P300 latency [ms] | 353.4 ± 16.2 | 364.0 ± 15.1 | .259 | −.13 | .647 |

*Note.* Difference wave: rare minus frequent stimuli. MWU = Mann-Whitney U test; Fz = frontal midline electrode; Cz = central midline electrode; Pz = parietal midline electrode. Responders n = 8; non-responders n = 7 (responders n = 7 for Cz and Pz latency). No result was significant.

**Figure S1**

*Grand average ERP components (frequent stimuli) of responders and non-responders by channel, collapsed localizer window of 289-410 ms post-stimulus (n=15). Shaded brands represent the standard error of the mean.*

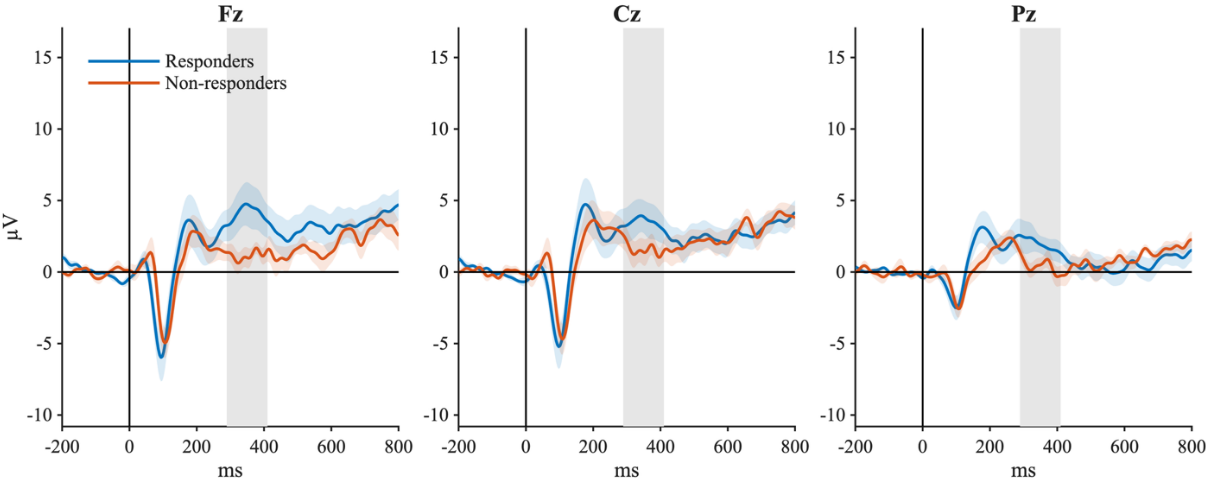



**Figure S2**

*Grand average ERP components (rare – frequent difference) of responders and non-responders by channel, collapsed localizer window of 289-410 ms post-stimulus (n=15). Note: Shaded brands represent the standard error of the mean.*

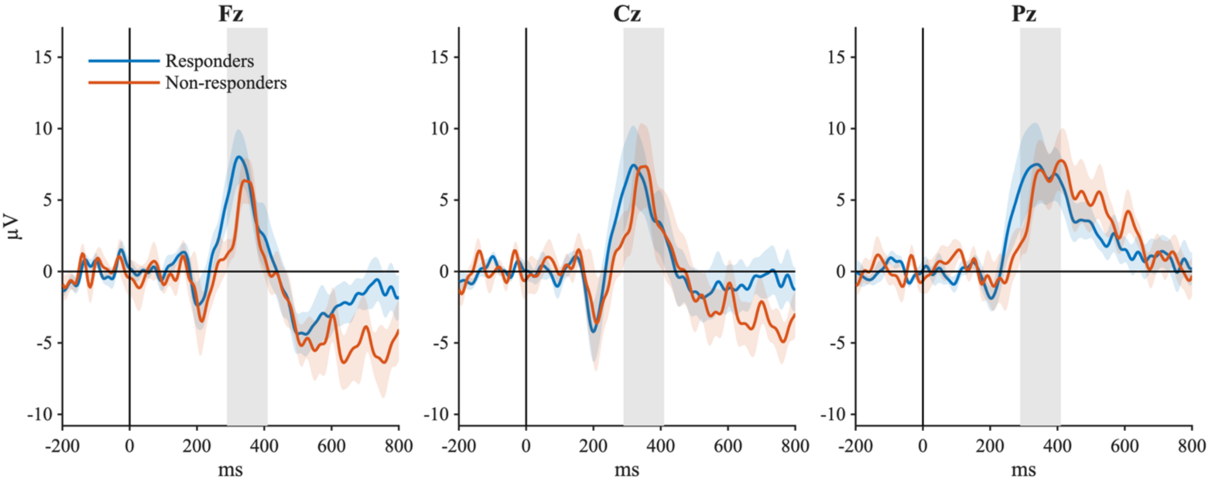
